# Phase coherence of multidien epilepsy cycles in longitudinal EEG and heart rate recordings

**DOI:** 10.64898/2026.12.17.26370509

**Authors:** Hongliu Yang, Sotirios Kalousios, Dhara Bhavsar, Jens Müller, Nicolas Zabler, Matthias Dümpelmann, Pedro F Viana, Mark P Richardson, Andreas Schulze-Bonhage, Ronald Tetzlaff

**Author notes:** **Correspondence to:** Hongliu Yang, Dresden University of Technology, Faculty of Electrical and Computer Engineering, Institute of Circuits and Systems, 01062 Dresden, Germany. These authors contributed equally to this work (Hongliu Yang, Sotirios Kalousios).

## Abstract

**Background:** Multidien cycles have been observed across diverse physiological modalities, including electroencephalographic and peripheral signals. Although these cycles have individually been associated with fluctuations in seizure risk over timescales ranging from days to weeks, their interrelationships remain poorly understood. Investigating how multidien rhythms interact across brain regions, including those beyond the typically sampled epileptogenic zone, and across physiological modalities may provide critical insights into the organization of brain–body networks and the dynamics of seizure susceptibility.

**Methods:** We investigated multidien cycles in intracranial EEG (iEEG) recordings from five canines with focal epilepsy and subcutaneous EEG (sqEEG) recordings from 15 human patients. Pairwise and group-level phase coherence were used to quantify cycle synchronization and phase relationships across different features and brain regions. Furthermore, we examined the relationship between sqEEG and heart rate (HR) cycles in four additional patients with simultaneous sqEEG and wearable multimodal recordings. Time-shifted surrogate cycles were used to assess the statistical significance of the observed coherence.

**Results:** Significant pairwise and group-level coherence was observed among iEEG cycles in all five canines, irrespective of feature type or recording location, including between hemispheres. Cycle phase differences were preferentially clustered around in-phase and anti-phase alignment. Similar coherence patterns were found in all 15 patients with sqEEG, supporting the findings in canines. Additionally, the four patients with multimodal recordings exhibited statistically significant coherence between sqEEG and HR cycles, suggesting coordination between cerebral and cardiovascular multidien rhythms. These findings remained robust across subgroups stratified by various clinical factors.

**Conclusion:** Our findings demonstrate coherent multidien activity across multiple EEG features and brain regions, alongside evidence of coordination between cerebral and cardiovascular rhythms. This widespread coherence suggests that multidien rhythms reflect coordinated physiological processes rather than isolated, independent phenomena. While the precise origins of this coherence remain elusive, our results reinforce the fundamental link between chronobiology and the modulation of seizure risk. This intermittent cross-signal synchronization warrants further investigation as a novel biomarker for seizure forecasting.

## Introduction

Epilepsy affects over 65 million people worldwide, with approximately one-third of patients suffering from drug-resistant seizures despite optimal medical therapy.^1^ While individual seizures are usually brief events of neurological dysfunction, their sudden onset introduces profound uncertainty that drives much of the associated morbidity, mortality, and psychosocial burden.^2,3^ For refractory patients, reliable seizure forecasting^4–7^ offers a transformative path toward improved quality of life and timely therapeutic interventions.

A pivotal paradigm shift in modern epileptology is the recognition that seizure risk is not random, but dynamically modulated by biological rhythms. Although temporal patterns in seizure frequency have been observed clinically for over a century, often linked to long-term behavioral and environmental factors such as sleep schedules, psychological stress, etc,^8–13^ early investigations were constrained by short-term recordings. Recent long-term monitoring via implantable and wearable devices^14–17^ has revealed that seizure susceptibility is governed by multi-scale cycles operating across circadian and multidien (multi-day) timescales.^18,19^ These rhythms are pervasive across diverse physiological signals—including intracranial electroencephalography (iEEG),^18,20–23^ interictal epileptiform activity (IEA),^19,24^ subcutaneous EEG (sqEEG),^25,26^ thalamic local field potentials,^27^ and heart rate (HR) dynamics^28,29^—with seizures preferentially occurring at specific phases of these underlying oscillations.^19,20,24^ Harnessing this phase dependency has recently enabled seizure forecasting models to achieve promising performance over multi-day horizons,^30,31^ although several challenges remain to be addressed before their clinical translation.^32^

Despite the widespread presence of multidien rhythms across brain and peripheral signals and the phase locking of seizures to these cycles, a fundamental question remains unresolved: how do these distinct cyclic dynamics interact? Establishing whether multidien oscillations across different brain regions and peripheral organ systems operate independently or in unison is crucial for elucidating the network mechanisms driving seizure susceptibility and providing deeper insights into chronobiology. This may, in turn, help refine multi-day forecasting algorithms and advance personalized epilepsy management strategies.

In this work, we systematically evaluate cycle phase coherence in humans and canines across distinct EEG features, spatially distributed cortical networks, and central cerebral versus peripheral autonomic (heart rate) dynamics. We demonstrate robust phase synchronization across examined physiological cycles. Crucially, phase shifts among cycles are non-random, consistently clustering near in-phase or anti-phase alignments. This striking synchronization points to a unified, global oscillatory framework coordinating both cerebral and cardiac dynamics. Such coordination may arise either from a centralized pacemaker mechanism, potentially responding to shared exogenous environmental influences, or from powerful mutual network coupling driving multi-day seizure vulnerability.

## Materials and Methods

### Data sets

Three datasets were used in this study.

The first dataset consists of iEEG recordings from five canines with focal epilepsy. These data were acquired using the NeuroVista system^15,16^ and made publicly available through the International Epilepsy EEG Portal (ieeg.org). Of the nine recordings shared through the portal, four were excluded due to low net adherence rates (< 0.7), which precluded reliable cycle extraction. The correspondence between the recording identifiers provided by the portal and the dog labels used in this study is presented in Supplementary Table S1. The signals were sampled at 400 Hz using four strip electrodes, each containing four contacts, with two electrodes placed on the cortical surface of each cerebral hemisphere. The recorded voltages, originally referenced to the common average, were re-referenced to a bipolar montage to eliminate inter-channel dependencies. This procedure yielded three bipolar channels per electrode, resulting in a total of 12 channels.

The second dataset comprises a cohort of 18 patients with sqEEG recordings acquired using the 24/7 EEG SubQ system (UNEEG Medical A/S, Denmark), implanted at the Freiburg Epilepsy Center (UKFR) during the ULTRA2 study. The third dataset comprises recordings from 10 patients enrolled in the SUBER study at King’s College London (KCL), who used the 24/7 EEG SubQ system alongside Fitbit Charge 3 or 4 wearable devices to monitor HR, step counts, and sleep parameters.^33^

The two-channel sqEEG device was implanted over each patient’s epileptic focus in either the right or left temporal or frontotemporal region or, in one case, the left centrotemporal region. The EEG signals were recorded at a sampling rate of 207.03 Hz using a bipolar montage with the central electrode serving as the common reference. The median sampling interval for HR values was 5 s.

For each patient, valid analysis intervals were identified based on the following criteria: (i) a recording duration of ≥ 100 days, (ii) recording gaps of ≤ 1 day, and (iii) an adherence rate of ≥ 0.7 for both EEG and HR recordings, where applicable. These criteria were met by 14 patients in the Freiburg cohort and five patients in the KCL cohort. Of the five, one met the criteria for EEG but did not have a valid HR interval (Supplementary Table S2). Each patient could contribute multiple valid analysis intervals.

### Preprocessing

iEEG signals were first notch-filtered at 60 Hz and its harmonics to remove power-line interference. For the sqEEG recordings, an additional artifact rejection step was applied to identify and exclude technical noise. A detailed description of the artifact rejection procedure is provided in the Supplementary Material (Section S-I).

### Features and cycle extraction

EEG features were extracted from non-overlapping 15-s segments. The feature set comprised features commonly used in previous seizure-prediction studies,^6^ including univariate features characterizing individual channels in the time and frequency domains, as well as bivariate features quantifying inter-channel linear correlations and nonlinear coherence. A complete list of the extracted features is provided in Supplementary Table S3 (Section S-II). To align with previous literature on HR cycles and reduce wearable measurement noise, HR values and time-matched sqEEG features were downsampled to one every 5 minutes^28^ using average binning. The Pearson correlation coefficient (PCC) was computed between all feature pairs.

To facilitate cycle extraction, missing values in feature time series were filled with Gaussian white noise for gaps lasting ≤ 9d in iEEG and ≤ 1d in sqEEG and HR (see the canine recording-gap analysis in Supplementary Table S1). The noise mean and standard deviation were estimated from segments immediately adjacent to each gap, with a duration equal to that of the gap. Intervals separated by gaps longer than these thresholds were processed independently and concatenated for coherence analyses.

To extract multidien cycles, the feature time series were band-pass filtered using a zero-phase, tenth-order Butterworth filter with cutoff frequencies of 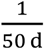 and 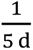.^32^ The instantaneous phase of these cycles was obtained using the Hilbert transform.^19^ Lastly, to mitigate the impact of boundary artifacts from the filtering and Hilbert transform operations^32^ on the subsequent coherence analysis, the first and last two weeks of data from each interval were excluded. In addition, intervals exhibiting visually evident boundary artifacts were manually excluded from the canine recordings (Supplementary Fig. S1). Retaining intervals affected by such artifacts could lead to spuriously elevated coherence among cycles.

### Phase coherence of cycles

Mean phase coherence (MPC) is a widely used metric for quantifying phase synchronization between oscillatory signals.^34^ Here, we derive measures to characterize the synchronization of feature cycles within an individual patient at both the pairwise and group levels. The phase coherence (*R*) between a pair of cycles *m* and *n* is defined as

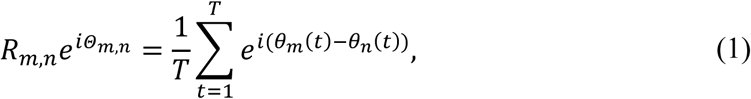

where *θ_m_*(*t*) and *θ_n_*(*t*) denote the instantaneous phases of the two cycles, respectively, while *Θ_m_*_,*n*_ denote the average relative phase shift between them. Based on these pairwise phase coherence measures, we define a global phase coherence metric, *R_p_*, as

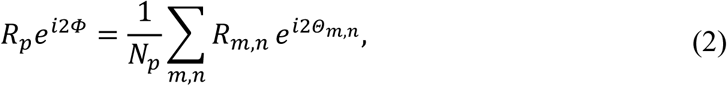

where *N_p_* is the number of cycle pairs, *Φ* represents the mean phase shift (modulo *π*). The metric *R_p_* resembles the two-dimensional Maier–Saupe order parameter used to characterize the orientational order of rod-like molecules in nematic liquid crystals.^35^ Multiplying *Θ_m_*_,*n*_ by a factor of two ensures that perfectly opposite (anti-phase) rhythms contribute to the global coherence metric instead of mathematically canceling out perfectly synchronized pairs (in-phase).

At the group level, i.e. across a collection of cycles within an individual subject, the instantaneous phase coherence (IPC) is defined as

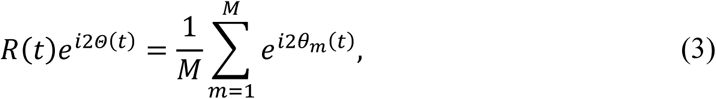

where *m* denotes the cycle index, *M* is the number of cycles, *R*(*t*) quantifies their instantaneous phase alignment, and *Θ*(*t*) represents their collective phase. The corresponding global phase coherence measure is given by the temporal average

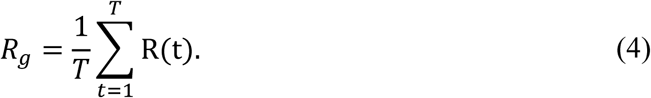

Correspondingly, a master cycle, *S*(*t*), can be constructed to summarize the collective oscillatory dynamics:

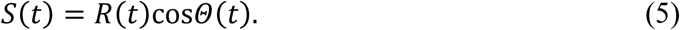

The master cycle is intended to capture the common oscillatory information shared across the collection of feature cycles.

Both *R_p_* and *R_g_* quantify cycle coherence, reflecting the degree of phase alignment among cycles, on a scale from 0 to 1. Beyond this shared functionality, the two approaches offer complementary analytical capabilities. The pairwise analysis, summarized by *R_p_*, allows us to investigate phase relationships between two subgroups of cycles, for example, EEG versus HR, or the left versus right hemisphere. In contrast, the group-level analysis, summarized globally by *R_g_*, provides access to additional collective properties of a cycle group, including the temporal evolution of its coherence, captured by IPC *R*(*t*), the collective phase *Θ*(*t*), and the derived master cycle *S*(*t*).

An overview of our analysis pipeline for cycle coherence is provided in Fig. 1.

**Figure 1.**
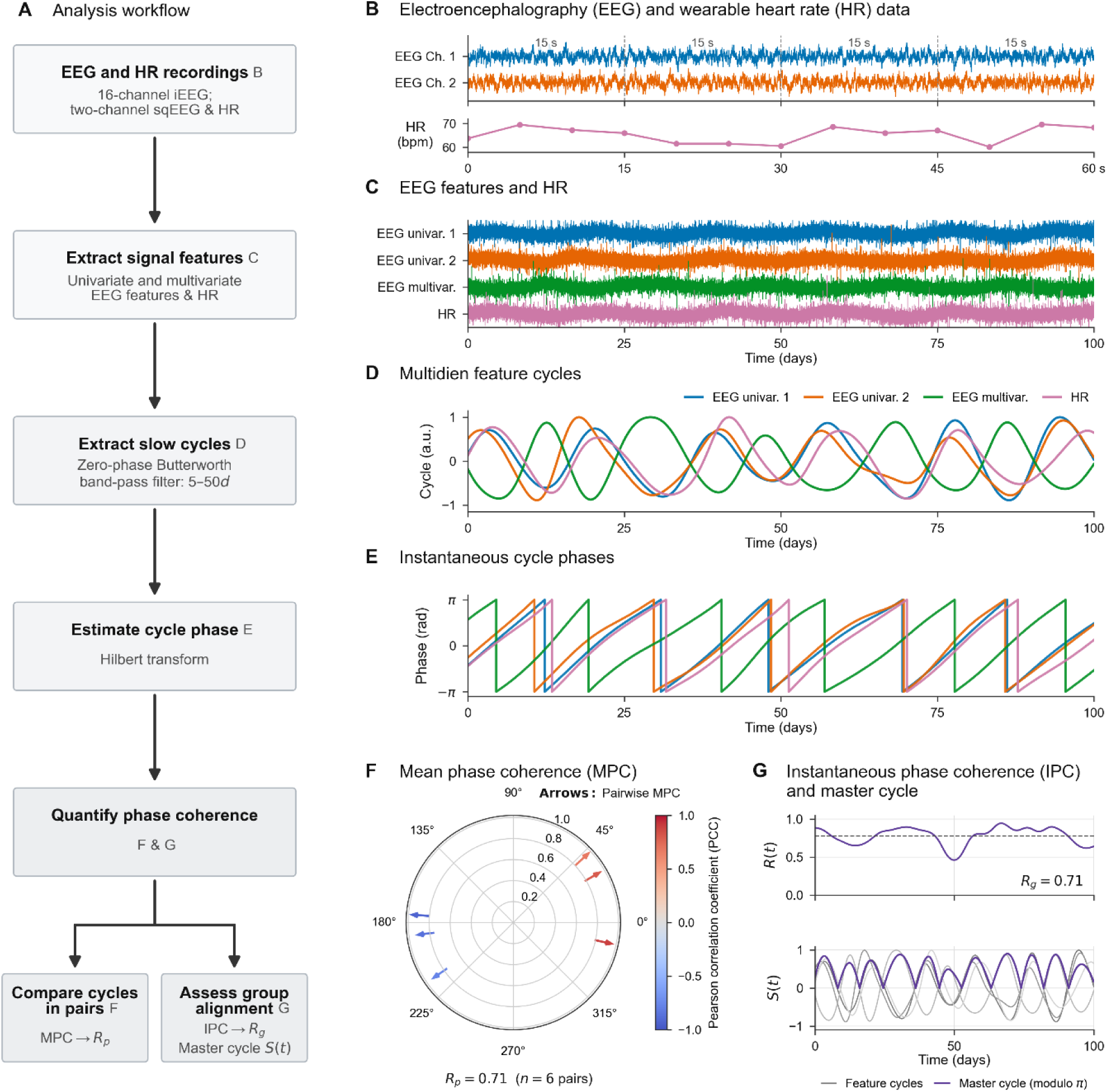
Overview of the analysis pipeline for cycle coherence. (**A**) Analysis flowchart. (**B**) EEG and HR signals as a function of time. (**C**) Extracted feature time series. (**D**) Multidien feature cycles over time. Each cycle is extracted from a feature time series using a wideband bandpass filter ([5d, 50d]) and may comprise multiple dominant frequency components. (**E**) Instantaneous cycle phase extracted via Hilbert transform. (**F**) Polar plot of the mean phase coherence (MPC) for cycle pairs. Each vector, extending from the origin to the arrowhead, represents the pairwise MPC magnitude *R* and mean phase angle *Θ* (Eq. (1)). The pairwise global coherence metric *R_p_* is calculated using Eq. (2). (**G**) *Top*: Instantaneous phase coherence (IPC), *R*(*t*) (Eq. (3)), across time for an ensemble of cycles. Its time average yields the group-level global coherence metric *R_g_* (see Eq. (4)). *Bottom*: Master cycle *S*(*t*) (Eq. (5)) along with individual feature cycles (in grey). Data shown are synthetic and the phase relationships are assigned manually for illustration purposes only. The π phase difference between observed cycles reflects a sign inversion of the same underlying cycles rather than distinct oscillatory dynamics. HR = heart rate; IPC = instantaneous phase coherence; MPC = mean phase coherence.

### Statistical analysis

The statistical significance of phase coherence was assessed using 200 and 1000 random time-shifted phase surrogates for the iEEG and sqEEG/HR data, respectively.^36^ The significance level was set at *α* = 0.05, and *p*-values were corrected for multiple comparisons using the Benjamini-Hochberg procedure (*p*_BH_).^37^ Ordinary least squares (OLS) regression and its nonparametric equivalent, Theil-Sen regression, were utilized to evaluate factors potentially influencing coherence. Differences in the distribution of coherence between channels, brain regions or patient groups were evaluated using the two-tailed Mann–Whitney U test.

## Results

### Coherence of iEEG cycles in canines

To investigate pairwise phase coherence among iEEG feature cycles, we consider four categories of cycle pairs: (i) all possible pairs among the considered cycles; (ii) heterogeneous (het) pairs, comprising cycles associated with different feature types; (iii) independent (ind) pairs, comprising cycles recorded from independent bipolar channels; and (iv) left-versus-right (LvR) pairs, comprising one cycle from each hemisphere. This stratification by feature type and electrode location allows us to investigate potential differences in phase coherence across subgroups of cycles. Polar plots of the MPC measures for these cycle pairs are presented in Fig. 2, using dog8 as an example. Each arrow represents the MPC *R* value and phase difference of a cycle pair, with its color indicating the PCC of the corresponding feature pair. The data points cluster around the in-phase and anti-phase alignment regimes, a pattern that persists across all four pair categories. Similar patterns are observed in the other canines. The anti-phase alignment reflects a sign inversion of the same underlying cycles rather than distinct oscillatory dynamics. Furthermore, regression analysis indicates that the observed coherence between cycle pairs can not be explained solely by correlations between the corresponding feature pairs (Supplementary Fig. S2).

**Figure 2.**
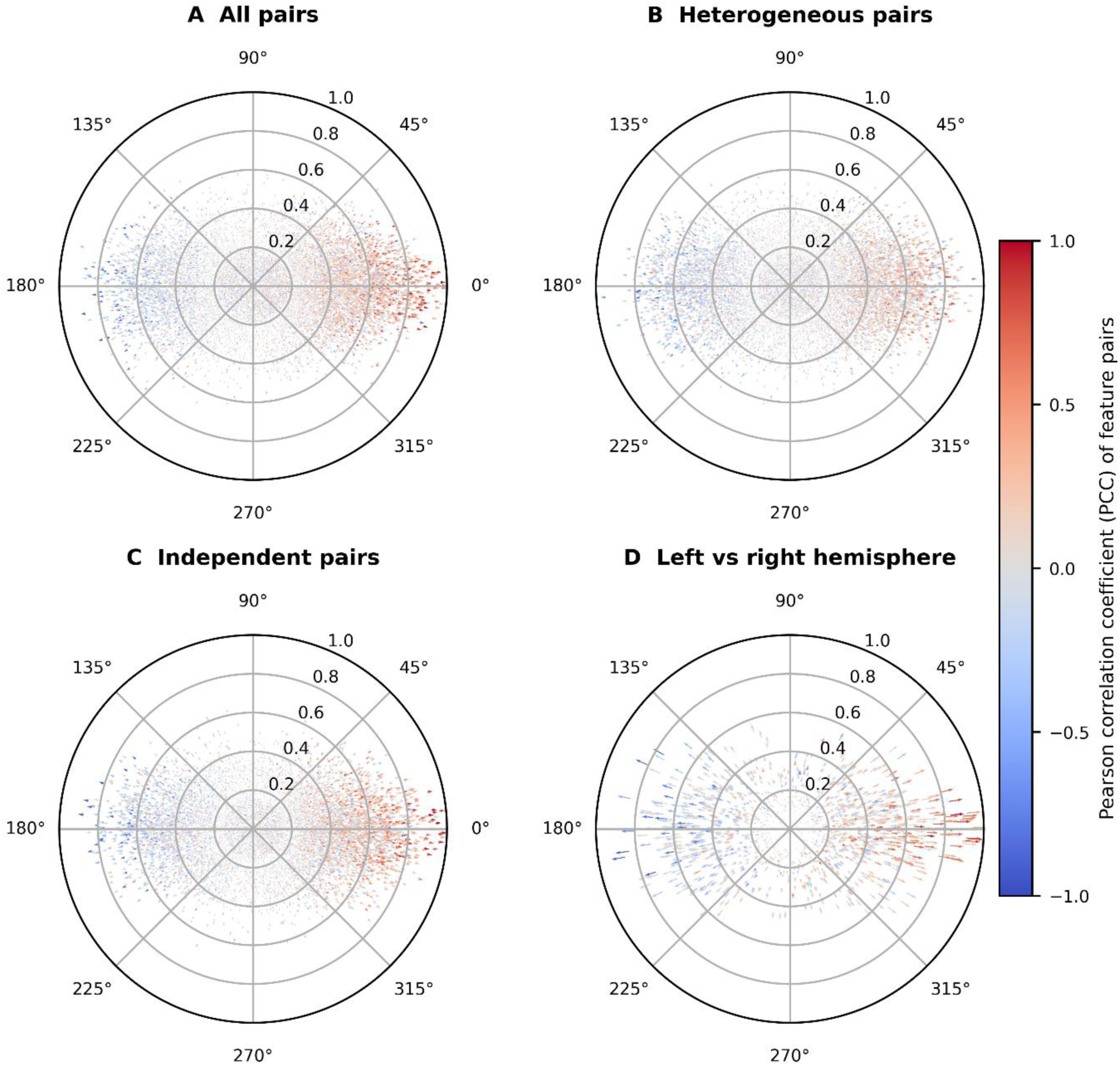
Pairwise mean phase coherence (MPC) of feature cycles in dog8. (**A**) All iEEG feature cycle pairs; (**B**) pairs comprising cycles associated with different feature types; (**C**) pairs comprising features from independent bipolar iEEG channels; and (**D**) pairs comprising features from opposite cerebral hemispheres. Each vector, extending from the origin to the arrowhead, represents the pairwise MPC magnitude *R_m,n_* and mean phase difference *Θ_m,n_* (Eq. (1)) of a cycle pair. Note the clustering of phase differences around in-phase and anti-phase alignments. This synchronization pattern is quantified by the global metric *R_p_* (Eq. (2)); summary values for all dogs are presented in Fig. 4 and Table 1. iEEG = intracranial EEG; MPC = mean phase coherence.

Pairwise phase coherence is quantified by the metric *R_p_*, defined in Eq. (2). The global phase coherence measures *R_p_* for all canines are presented in Fig. 4A, together with the distributions obtained from time-shifted surrogate cycles to assess statistical significance. For all five canines and across all four pair categories, the Benjamini-Hochberg-adjusted *p*-values (*p*_BH_) are below 0.005 (based on 200 surrogate realizations). These results support the statistical significance of the observed phase coherence among cycles. For each canine, the *R_p_* values are nearly identical across the different pair categories defined by feature type and electrode location. Across canines, *R_p_* varies markedly, reflecting substantial inter-individual variation in the degree of phase coherence among EEG cycles. Furthermore, the negligible phase shift (*Θ* ≈ 0; see Table 1) indicates predominantly in-phase or anti-phase synchronization, irrespective of feature type or electrode location. This suggests that different features and recordings from distinct brain regions exhibit the same multidien rhythms. Notably, the phase lag between cycles recorded from the two hemispheres is negligible.

**Figure 3.**
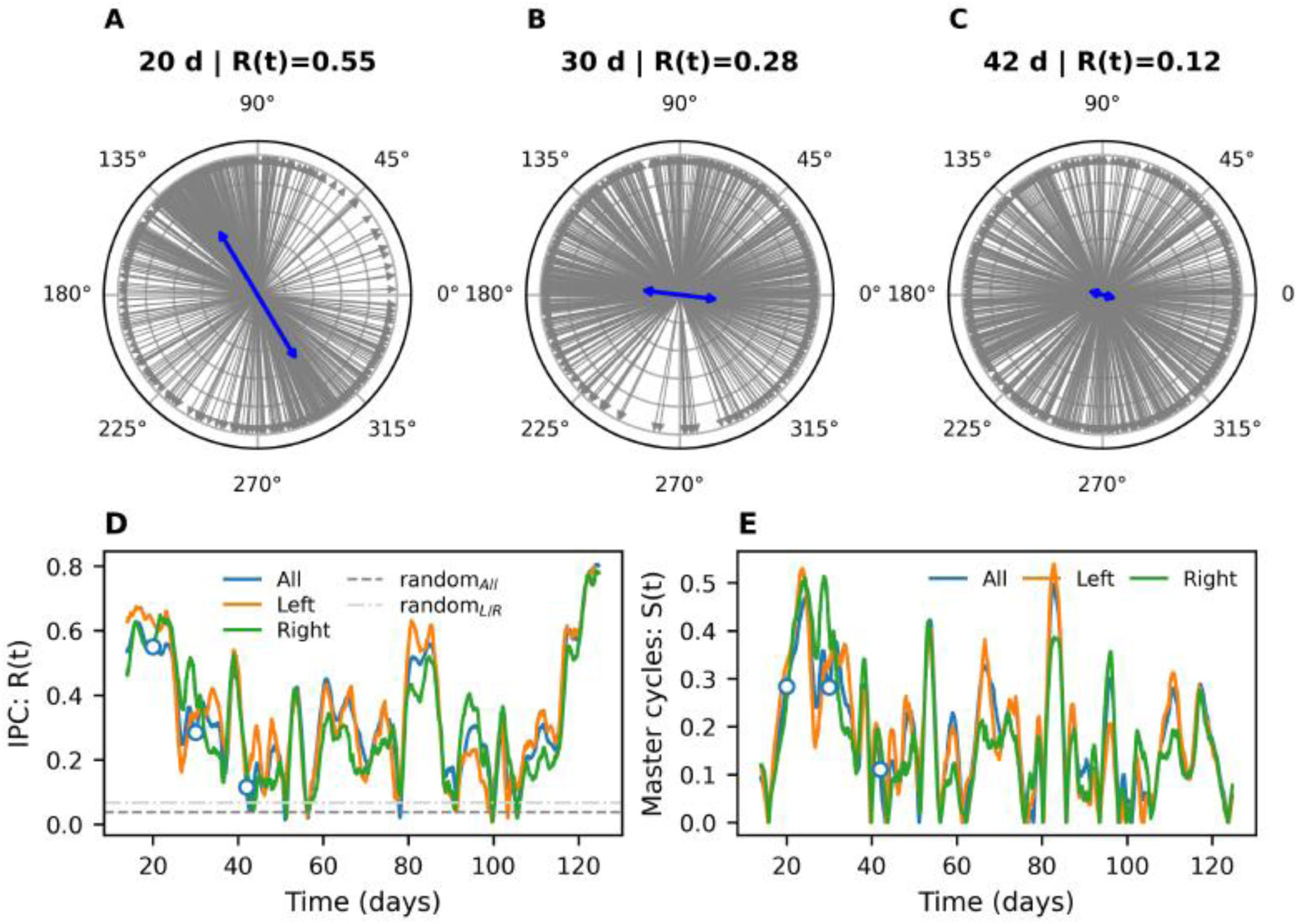
Snapshots of cycle-phase clustering and temporal evolution of group-level instantaneous phase coherence (IPC) and the corresponding master cycle in dog8. (A–C) Snapshots showing the phase-clustering of cycles at selected time points, with the corresponding days highlighted in panels D and E. The length and orientation of the blue director indicate the IPC *R*(*t*) and collective phase angle *Θ*(*t*), respectively, as defined in Eq. (3). (D) The IPC *R*(*t*) and (E) the corresponding master cycle *S*(*t*) (Eq. (5)) are shown for cycles from the left hemisphere, the right hemisphere, and both hemispheres combined. In panel D, the random baseline represents the expected IPC for a random sample drawn from a circular uniform distribution with the same group size,^38^ providing an additional reference alongside the surrogate-based significance analysis in Fig. 4. The corresponding global phase coherence values across all dogs are summarized in Fig. 4 and Table 1. IPC = instantaneous phase coherence.

**Figure 4.**
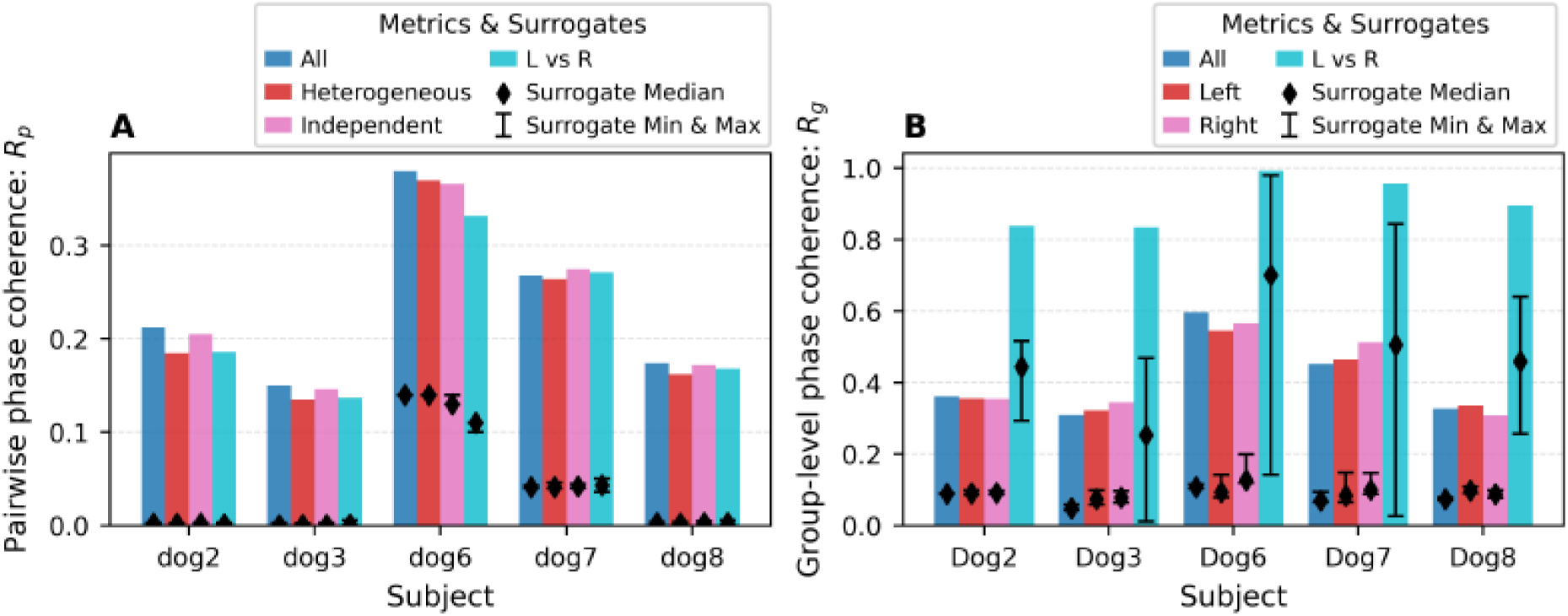
Global phase coherence metrics across dogs. (**A**) Pairwise global phase coherence *R_p_*; (**B**) group-level global phase coherence *R_g_*. Surrogate-cycle statistics are shown to assess the significance of the observed *R_p_* and *R_g_*. All investigated cases showed significant coherence relative to the surrogate distributions (*P* < 0.005, based on 200 surrogate realizations). The corresponding metric values are reported in Table 1.

Phase coherence among iEEG feature cycles can also be characterized at the group level using the IPC and *R_g_* metrics defined in Eq. (3) and (4). The group-level phase coherence is illustrated in Fig. 3A–C for three representative time points in dog8. The cycles tend to aggregate into two clusters whose centers are separated by a phase difference of approximately *π*, with the degree of clustering fluctuating over time. Again, the *π* phase difference arises simply from the sign inversion of the same underlying cycles. The temporal evolution of the IPC, which quantifies the degree of such phase clustering, is shown in Fig. 3D, together with the corresponding master cycles in panel E. For this group-level analysis, we consider three distinct cycle groups defined by their hemispheric origin: cycles from the left hemisphere, cycles from the right hemisphere, and cycles from both hemispheres combined. To facilitate the interpretation of IPC values, random baselines are included in panel D. These baselines represent the expected IPC values for random samples of the same group size drawn from a circular uniform distribution.^38^ This provides an additional reference for interpreting IPC values, alongside the statistical significance assessment based on time-shift surrogates. The observed IPC values fluctuate over time but remain substantially above these baselines for most of the recording period. Moreover, visual inspection reveals good temporal alignment among the three master cycles.

A global measure of group-level phase coherence, *R_g_*, was calculated for each individual canine, as defined in Eq. (4). The resulting values for all canines are presented in Fig. 4B, together with the corresponding surrogate-cycle distributions. Within each subject, *R_g_* varies only slightly across the different cycle groups, with the largest difference being *ΔR* = 0.1 observed in dog7. By contrast, the variation across subjects is considerably larger. This further demonstrates inter-individual variation in the degree of coherence among iEEG cycles. Additionally, the MPC *R* values between the two master cycles representing the left and right hemispheres are presented to provide a supplementary measure of interhemispheric coherence to aforementioned *R_p_* for LvR pairs. In all cases, the estimated *p*_BH_ are below 0.005. These findings confirm the presence of in-phase or anti-phase synchronization at the group level, supporting the global nature of multidien cycles across the canine brain. Given the broad spread of the corresponding surrogate distributions across all dogs (see Fig. 4B), the MPC metric calculated between the left- and right-hemisphere master cycles appears more susceptible to noise and should therefore be used with caution.

A summary of the phase coherence metrics discussed above for the canine iEEG cycles is provided in Table 1.

**Table 1:** Summary of global pairwise and group-level phase coherence metrics *R_p_* and *R_g_* for canine iEEG recordings.

| Subject | Days | Sz | Adh<sup>a</sup> | *R<sub>p</sub>*<br>(Θ [rad]) |  |  |  | *R<sub>g</sub>*<br>(Θ [rad]) |  |  |  |
|  |  |  |  | All | Het | Ind | L vs R | Global | Left | Right | L vs R |
|---|---|---|---|---|---|---|---|---|---|---|---|
| dog2 | 475 | 45 | 0.91 | 0.21<br>*(-0.04)* | 0.19<br>*(-0.05)* | 0.21<br>*(-0.03)* | 0.19<br>*(-0.03)* | 0.36 | 0.36 | 0.35 | 0.84<br>*(-0.02)* |
| dog3 | 451 | 65 | 0.96 | 0.15<br>*(0.10)* | 0.14<br>*(0.11)* | 0.15<br>*(0.10)* | 0.14<br>*(0.10)* | 0.31 | 0.32 | 0.35 | 0.84<br>*(-0.03)* |
| dog6 | 46 | 46 | 0.91 | 0.38<br>*(-0.09)* | 0.37<br>*(-0.09)* | 0.37<br>*(-0.07)* | 0.33<br>*(0.01)* | 0.60 | 0.54 | 0.57 | 0.99<br>*(-0.01)* |
| dog7 | 54 | 2 | 0.98 | 0.27<br>*(0.00)* | 0.26<br>*(0.01)* | 0.28<br>*(0.00)* | 0.27<br>*(0.01)* | 0.45 | 0.46 | 0.55 | 0.96<br>*(-0.11)* |
| dog8 | 330 | 15 | 0.97 | 0.17<br>*(0.02)* | 0.16<br>*(0.03)* | 0.17<br>*(0.02)* | 0.17<br>*(0.01)* | 0.33 | 0.34 | 0.31 | 0.90<br>*(0.00)* |

<sup>a</sup> Evaluated after excluding recording gaps of ≥9 days.
Sz: seizure count; Adh: adherence rate; iEEG: intracranial electroencephalography; All: all cycle pairs; Het: heterogeneous pairs; Ind: independent pairs; L vs R: pairs comprising one (master) cycle from each hemisphere. *R<sub>p</sub>*: pairwise phase coherence; *R<sub>g</sub>*: group-level phase coherence; Θ: phase offset, given in radians in parentheses beneath the coherence value.

### Coherence of sqEEG cycles in humans

In the sqEEG recordings from human patients (*n* = 15), pairwise relationships across different features and the two channels exhibited the same preferential in-phase and anti-phase behavior as observed in the canine iEEG recordings. The global coherence metric *R_p_* for pairwise analysis was 0.28 ±0.06 (mean ± SD), with a near-zero phase shift (*Θ* = −0.02 ± 0.03 rad). At the group level, the global coherence metric *R_g_* was 0.38 ± 0.05 (*p*_BH_ < 0.001). Although the device is implanted unilaterally, both metrics (Table 2) provide evidence that the two recorded channels exhibit a common underlying rhythm regardless of their specific anatomical location within the regions sampled in our cohort (Supplementary Table S2).

To rule out potential sources of spurious coherence, we conducted two subanalyses. First, since any correlated feature pair is expected to exhibit phase coherence, we evaluated this relationship using OLS regression. We found that pairwise MPC is only partially explained by the absolute PCC magnitude (*R*^2^ = 0.38), with an intercept of 0.18. This suggests, that despite a positive association (the slope *β* = 0.51), MPC is not solely driven by PCC (Supplementary Fig. S3).

Second, we aimed to exclude the possibility that the observed coherence resulted from the central electrode acting as a common reference in this two-channel bipolar montage. A third bipolar channel was created from the distal to the proximal electrode of the UNEEG implant, and all experiments were repeated. The results were virtually identical to those presented here. Note that pairwise analysis alone cannot rule out this possibility because information overlap between the two cycles within each pair remains unavoidable even after adding the third channel. However, the group-level analysis argues against it: three distinct preferred collective orientations, matching the three independent recording channels, would be expected if overlap alone accounted for the coherence, contrary to our observations.

**Table 2:** Summary of global pairwise and group-level phase coherence metrics for the sqEEG cohort.^a^.

| Subject | Days | Sz | Adh sqEEG | Adh HR | Pairwise |  |  |  |  |  | Group-level |  |
|  |  |  |  |  | *R<sub>p</sub>* | *Θ*<br>(rad) | *p<sub>BH</sub>* | *R<sub>p,HR</sub>* | *Θ<sub>HR</sub>*<br>(rad) | *p<sub>BH</sub>* | *R<sub>g</sub>* | *p<sub>BH</sub>* |
|---|---|---|---|---|---|---|---|---|---|---|---|---|
| UKFR-01 | 394 | 245 | 0.96 | - | 0.37 | -0.04 | 0.0009 | - | - | - | 0.44 | 0.0009 |
| UKFR-03 | 277 | 59 | 0.96 | - | 0.31 | 0.00 | 0.0009 | - | - | - | 0.38 | 0.0009 |
| UKFR-04 | 198 | 64 | 0.91 | - | 0.34 | -0.05 | 0.0009 | - | - | - | 0.42 | 0.0009 |
| UKFR-05 | 163 | 46 | 0.99 | - | 0.20 | -0.02 | 0.0009 | - | - | - | 0.32 | 0.0009 |
| UKFR-07 | 132 | 13 | 0.94 | - | 0.27 | -0.05 | 0.0009 | - | - | - | 0.35 | 0.0009 |
| UKFR-09 | 301 | 0 | 0.97 | - | 0.19 | -0.02 | 0.0009 | - | - | - | 0.31 | 0.0009 |
| UKFR-10 | 162 | 0 | 0.85 | - | 0.30 | 0.03 | 0.0009 | - | - | - | 0.43 | 0.0009 |
| UKFR-11 | 137 | 0 | 0.74 | - | 0.38 | 0.00 | 0.0009 | - | - | - | 0.48 | 0.0009 |
| UKFR-12 | 125 | 28 | 0.98 | - | 0.32 | 0.04 | 0.0009 | - | - | - | 0.37 | 0.0009 |
| UKFR-14 | 350 | 5 | 0.98 | - | 0.21 | -0.07 | 0.0009 | - | - | - | 0.36 | 0.0009 |
| UKFR-15 | 326 | 30 | 0.91 | - | 0.28 | -0.05 | 0.0009 | - | - | - | 0.36 | 0.0009 |
| UKFR-16 | 128 | 6 | 0.93 | - | 0.23 | -0.01 | 0.0009 | - | - | - | 0.40 | 0.0009 |
| UKFR-17 | 217 | 13 | 0.95 | - | 0.22 | -0.04 | 0.0009 | - | - | - | 0.33 | 0.0009 |
| UKFR-18 | 109 | 3 | 0.93 | - | 0.27 | -0.01 | 0.0009 | - | - | - | 0.41 | 0.0009 |
| 1JSZ6 | 310 | 47 | 0.95 | 0.96 | 0.26 | -0.02 | 0.0009 | 0.26 | -0.02 | 0.0013 | 0.38 | 0.0009 |
| 3ZL8B | 538 | 54 | 0.91 | 0.93 | 0.29 | 0.05 | 0.0009 | 0.12 | 0.21 | 0.0013 | 0.38 | 0.0009 |
| F88R2<sup>b</sup> | 259 | 52 | 0.87 | 0.98 | 0.19 | 0.00 | 0.0009 | 0.06 | -0.02 | 0.0139 | 0.32 | 0.0009 |
| ZBJBD | 416 | 47 | 0.92 | 0.97 | 0.35 | -0.02 | 0.0009 | 0.09 | 0.31 | 0.0013 | 0.41 | 0.0009 |
| PN12G<sup>c</sup> | 438 | 132 | 0.99 | - | 0.35 | 0.00 | 0.0009 | - | - | - | 0.45 | 0.0009 |

<sup>a</sup> All metrics reported only for used intervals.
<sup>b</sup> Patient implanted twice.
<sup>c</sup> No valid HR interval.
Sz: seizure count; Adh: adherence rate; sqEEG: subcutaneous electroencephalography; HR: heart rate; *R<sub>p</sub>*: pairwise phase coherence; *R<sub>p,HR</sub>*: pairwise phase coherence with HR; *R<sub>g</sub>*: group-level phase coherence; Θ: phase offset; *Θ<sub>HR</sub>*: phase offset with HR; rad: radians; *p<sub>BH</sub>*: p-value adjusted using the Benjamini–Hochberg procedure. A dash indicates that no value is reported.

### Coherence between sqEEG and HR cycles in humans

In four patients with concurrent sqEEG and wearable HR recordings, we first evaluated the coherence among all feature cycle pairs, including both EEG-EEG and EEG-HR pairs, within a single combined analysis (Fig. 5A-D). The global coherence metric from the pairwise analysis (*R_p_*) was 0.27 ± 0.06 with a zero-lag phase relationship (*Θ* = 0.00 ± 0.04 rad), while the global metric of the group-level analysis (*R_g_*) averaged 0.37 ± 0.03 (*p*_BH_ < 0.001). However, owing to the imbalance in the numbers of EEG and HR cycles (20:1), the obtained metrics are biased strongly by the intra-modality coherence of the EEG population.

**Figure 5.**
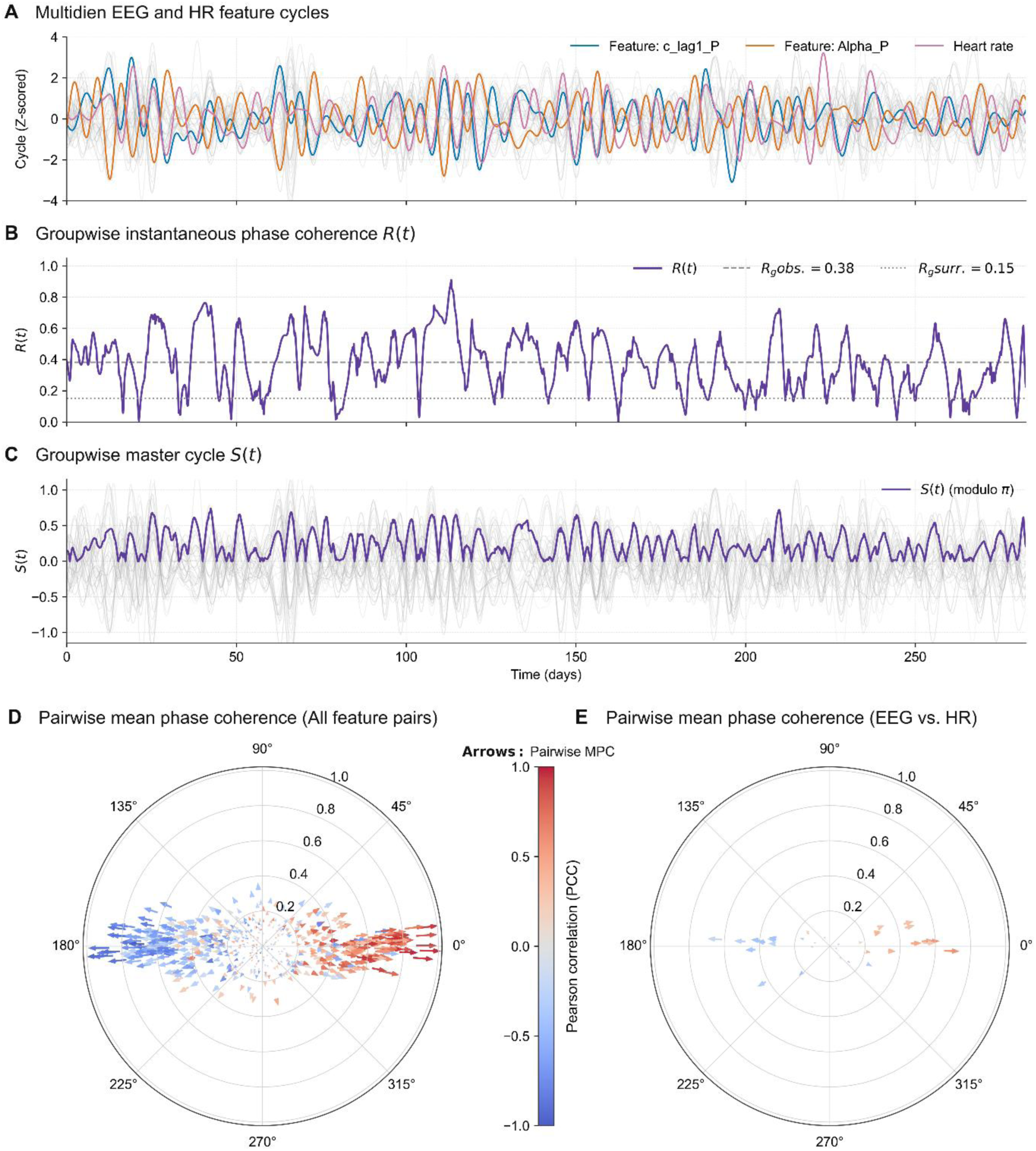
Global phase and pairwise EEG–HR coherence for patient 1JSZ6. (**A**) Multidien HR and EEG cycles showing both in-phase and anti-phase relationships. The suffix ‘_P’ refers to the proximal device channel. (**B**) The group-level IPC *R*(*t*) along with the observed *R_g_* value. Surrogate-cycle statistics are shown to assess significance. (**C**) The global master multiday cycle modulo π. (**D**) All pairwise relationships between different EEG cycles and EEG–HR cycles. (**E**) Pairwise relationships between EEG–HR cycles only. HR = heart rate; IPC = instantaneous phase coherence.

We therefore further investigated the cross-modality relationship by restricting the pairwise analysis to EEG-HR pairs (Fig. 5E). Here, the global coherence metric (*R_p_*_,*HR*_) was 0.13 ±0.09, with significant synchronization observed across all patients (*p*_BH_ < 0.05). The corresponding phase angle (*Θ*_HR_) was 0.12 ±0.17 rad, indicating greater variability in the cross-modality phase relationship than in the combined pair analysis.

To assess the potential influence of noise in the wearable HR recordings, we conducted a secondary sensitivity analysis using different bin sizes (1, 5, 15, 30, and 60 min) for downsampling the HR and EEG recordings. In three of the four patients, *R_p_*_,*HR*_ remained significant across all bin sizes, with patient F88R2 being the only exception (Supplementary Fig. S4). For two patients with higher *R_p_*_,*HR*_, the variation of *R_p_*_,*HR*_ across bin sizes was very low and was accompanied by low variability in the circular phase angle (*Θ*_HR_) (Supplementary Table S4). This stability of phase-coherence metrics across bin sizes suggests a high signal-to-noise ratio (SNR) in their wearable recordings. Conversely, the remaining two patients, with lower *R_p_*_,*HR*_, showed greater sensitivity to temporal aggregation. Given that three of four patients showed significant alignment across all bin sizes, this increased variability, especially in patient F88R2, who had the lowest *R_p_*_,*HR*_, likely reflects a lower SNR in those specific recordings rather than spurious EEG-HR coupling across the cohort as a whole.

### Clinical factors associated with coherence

The size of the human sqEEG cohort allowed us to investigate whether global coherence varied across different patient groupings. Among the 19 patients with SqEEG recordings, both global coherence measures *R_p_* and *R_g_* were highly comparable between the UKFR (*n* = 14) and KCL (*n* = 5) cohorts (*p* > 0.05, two-tailed Mann–Whitney U tests). Similar results were obtained when we tested for implantation side, sex and whether seizures were recorded during monitoring (Supplementary Table S5).

We further utilized Theil-Sen regression to assess whether continuous clinical variables were associated with global coherence, including adherence rate, total recording duration, seizure counts and age (Table 2 and Supplementary Table S2). None of these factors proved to be significant predictors of either the *R_p_* or *R_g_* values (Supplementary Table S6).

## Discussion

### Cycle phase synchronization is universal and robust

As shown in Table 1 and 2, in-/anti-phase synchronization of feature cycles is consistently observed in both canines and humans, across different feature types, electrode recording locations, as well as between EEG and HR signals. When features are extracted from the same channel, they are simply different transformations of the same underlying signal. It is therefore natural that the resulting feature cycles share similar underlying dynamics. In this sense, phase locking of seizures to multidien cycles, as reported for similar and different datasets,^19–21,26,28^ is expected across a broad range of features, rather than being restricted to previously reported examples, such as the count of interictal epileptiform activities (IEAs)^19,24^ or measures of critical slowing down.^20^

The synchronization of EEG cycles across different channels and hemispheres (Fig. 2) suggests that the underlying multidien brain cycles are global rather than confined to specific regions. Previous studies have usually relied on intracranial or subscalp devices to sample the epileptogenic zone,^19,26^ while deep brain stimulation recordings have provided insight into a broader epileptogenic network through sampling of the anterior thalamus.^27^ By contrast, coherence observed in bilaterally implanted dogs with focal onset epilepsy provides evidence that the influence of multidien cycles extend beyond the presumed epileptogenic network into the contralateral hemisphere. These findings suggest also that monitoring multidien cycles to assess seizure risk may not require recordings directly from the epileptogenic zone, offering greater flexibility in recording locations.

The observed synchronization between SqEEG and HR cycles indicates coordination between cerebral and cardiovascular multidien dynamics. This potentially explains, at least in part, the previously reported phase locking of seizures to HR cycles.^28,29^

It is important to note that cycles extracted from different features, recording locations, and physiological signals may be subject to different levels of noise. Combining multiple cycles may therefore provide a more robust representation of the underlying dynamics. Alternatively, the master cycle *S*(*t*) (Eq. (5)), which captures the collective dynamics of an ensemble of cycles, could be used.

Comparative analyses stratified by patient subgroups showed that the coherence metrics were comparable between the two centers (UKFR and KCL), sexes, the recorded hemisphere, as well as between patients with and without recorded seizures. The latter finding was further supported by Theil–Sen regression analyses, which revealed no clear association between either *R_p_* or *R_g_* and seizure count. Together, these results suggest that cycle-phase synchronization is robust across patients and largely independent of seizure occurrence or frequency. Notably, previous studies have reported a reduction in multidien IEA cycle strength in patients responding to antiseizure medication (ASM) treatment.^39^ Our findings suggest that phase synchronization between cycles may nevertheless be preserved across patients, irrespective of potential treatment-related changes in cycle strength, highlighting that cycle strength and phase synchronization may represent distinct properties of multidien dynamics.

### Variation in cycle phase coherence

In addition to its widespread occurrence, cycle phase synchronization exhibits substantial variation across subjects and over time. Across canine subjects, the pairwise coherence measure *R_p_* for all cycle pairs had a median of 0.21 (interquartile range [IQR]: 0.10). For group-level coherence *R_g_* across all cycles, the corresponding median was 0.19 (IQR: 0.10). The ratios of IQR to median were similar for the two measures, at approximately 50%. Across the 19 human patients with SqEEG recordings, the IQR-to-median ratios were approximately 36% and 16% for *R_p_* and *R_g_*, respectively. For SqEEG–HR synchronization in the four patients included in that analysis, the ratio was higher, at 69%. This variation in synchronization strength across subjects may reflect differences in the degree to which individuals are entrained to a common exogenous environmental rhythm or, if the underlying rhythms are endogenous, differences in the strength of coupling among physiological subsystems.

The synchronization measures also exhibit pronounced temporal fluctuations, as illustrated in IPC (Fig. 3D, Fig. 5B). Such temporal variability was observed across all subjects investigated and may reflect changes in the collective dynamics of the body. How these fluctuations relate to the collective cycle and seizure susceptibility remains to be explored.

### Origin of the global multidien cycle

Multidien cycles have been reported across sexes, age groups and species, although their underlying mechanisms remain poorly understood.^40–42^ One proposed explanation for the emergence of such rhythms is that interactions between coupled biological oscillators generate longer-term rhythms. In support of this hypothesis, Leguia et al. demonstrated that coupled circadian oscillators can generate weekly and monthly rhythms though the biological basis of the hour-scale coupling delays assumed remains to be established.^43^

Our observation of widespread phase coherence across recording locations and signal modalities suggests that multidien cycles exhibit coordinated temporal dynamics across spatial and measurement domains. However, coherence is imperfect, potentially reflecting methodological limitations, such as the difficulty of capturing the anharmonic nature of the cycles using bandpass filtering, or genuine spatial heterogeneity in cycle dynamics. Importantly, our findings do not distinguish between endogenous and exogenous mechanisms underlying this coordination. Further investigation of phase coherence, particularly its temporal fluctuations as quantified by IPC *R*(*t*), may provide insights into the organization and maintenance of the global multidien cycle and help evaluate potential network-based mechanisms.

### Relation to prior studies

Gregg et al. were among the first to investigate multidien cycles using concurrent chronic recordings of IEA and multiple wearable physiological signals.^44^ Multidien cycles were observed across all recorded signal types and 10 patients with focal epilepsy, and seizure phase-locking to these cycles was examined. Unlike our approach, which extracts a single multidien component using a wide-band filter, they identified multiple cycles within different period ranges using narrow-band filters. They further quantified the frequency-dependent coupling between IEA and wearable signals using magnitude-squared linear coherence. Based on their Fig. S9, the median coherence was approximately 0.82 for circadian and 0.15 for multidien cycles. However, this measure characterizes the strength of frequency-specific coupling rather than the phase offset between individual cycle trajectories, and therefore does not directly resolve the in-phase and anti-phase relationships examined in our study.

Ojemann et al. investigated the relationship between inter-ictal EEG features and multidien IEA cycle phase in 20 patients implanted with responsive neurostimulation (RNS) devices.^45^ For each patient, they selected the multidien component most strongly phase-locked to seizures and categorized its phase into four bins: peak, falling, trough, and rising. Using background EEG features, they trained support vector machines to distinguish between those bins. The peak-versus-trough classifier achieved a median AUC of 0.63 (IQR: 0.56–0.67). In contrast to our approach, they examined how short-window EEG features varied with the phase of a selected IEA cycle, rather than extracting and comparing the multidien cycle phase of EEG features.

Khambhati et al. studied 15 adults with bitemporal epilepsy using concurrent IEA recordings and scheduled ECoGs.^46^ They found that fluctuations in hippocampal functional connectivity (FC) were associated with the phase of multidien IEA cycles and could be used to forecast next-day seizure risk. The FC-based model achieved a mean AUC of 0.63 ± 0.10, comparable to the noncausal model based directly on the IEA cycle (0.61 ± 0.12), whereas a model based on spectral band-power features performed near chance (0.49 ± 0.06). Interestingly, the FC–IEA phase–template map in their Fig. 1(e) suggests an approximately *π* phase offset between local and long-range FC feature groups, whereas spectral band-power features shown in their Extended Data Fig. 5 exhibit more similar phase profiles. This contrasting phase organization may help explain the predictive value of FC features. Although their analysis relied on short-window EEG features rather than independently extracted cycles, these findings are qualitatively consistent with our observation of both in-phase and anti-phase synchronization among multidien cycles.

### Limitations and future directions

The main limitation of this study is the relatively small cohort size. Only five canine recordings met the inclusion criteria for the analysis of bilateral iEEG recordings, and only four human patients from a single center were available for the cross-modal coherence analysis between sqEEG and HR. Larger, multicenter studies with long-term recordings are needed to validate these findings and assess their generalizability across populations and recording centers.

A healthy control group was not included in the comparative analyses. In individuals without epilepsy, multidien cyclic variations have been described in hormone levels,^47^ as well as in HR and body temperature among 92,000 longitudinal study participants.^48,49^ Future studies could extend our analysis to healthy controls to determine whether the observed multidien cycle synchronization is specific to epilepsy or reflects a more general property of physiological rhythms. Long-term sqEEG recordings from healthy individuals, such as those reported by Ahrens et al.,^50^ could provide a useful reference.

Cardiovascular artifacts^51^ remain a potential technical confounder in our sqEEG–HR coupling analysis. Although not visibly apparent in the recorded sqEEG signals, two distinct mechanisms warrant consideration: the cardiac field artifact (CFA), arising from the volume conduction of cardiac electric activity, and the mechanical pulsatile artifact, caused by mechanical displacement of the sensor due to arterial pulsations. While the small inter-electrode distance in our UNEEG bipolar montage can attenuate the CFA, both mechanisms could systematically influence the extracted features. Nonetheless, linear regression analyses indicate that correlations between HR and EEG features alone explain only a limited proportion of the observed cycle coherence (Supplementary Fig. S5).

So far, cross-modal coherence was investigated only between sqEEG and HR. Extending this analysis to additional physiological modalities would help to directly determine whether the observed coordination reflects a broader organizational property of multidien dynamics across the brain–body system.

Finally, our approach to cycle extraction relies on band-pass filtering, a standard method for cycle analysis. However, given the potentially anharmonic nature of the underlying collective dynamics, it remains unclear how faithfully the extracted cycles represent the underlying oscillatory processes.

## Conclusion

In this study, we investigated phase relationships among multidien cycles and identified statistically significant in-phase and anti-phase synchronization within iEEG and sqEEG recordings, as well as across modalities, specifically between sqEEG and HR. This synchronization was consistently observed across different feature types and electrode locations, and remained robust across patient subgroups stratified by recording center and seizure count.

Our complementary pairwise and group-level coherence analyses provide different ways to characterize the organization of multidien cycles. Pairwise analysis quantifies phase coherence between subgroups of cycles, for example, between the left and right hemispheres, whereas group-level analysis captures the collective dynamics of cycle ensembles, including temporal fluctuations in group coherence and the collective phase represented by the master cycle.

The widespread occurrence of phase synchronization suggests coordinated temporal organization of multidien oscillatory activity across the brain–body system. These findings may contribute to a better understanding of the mechanisms underlying multidien cycle dynamics from a chronobiological perspective and may have implications for seizure forecasting. In particular, the master cycle and temporal fluctuations in group coherence could provide novel features for forecasting seizure risk. Their predictive utility remains to be investigated in future studies.

## Data availability

Canine NeuroVista iEEGs are publicly available on the International Epilepsy EEG Portal (ieeg.org). Human sqEEG data from three SUBER patients have been made available through an open-source seizure prediction challenge in 2025. Additional data availability from SUBER will be subject to the providers’ consideration and completion of a data sharing agreement. Access to the Freiburg dataset is restricted by applicable legal and data protection regulations.

## Acknowledgements

This work was funded by the Deutsche Forschungsgemeinschaft (DFG, German Research Foundation) with project number 537857806. The authors gratefully acknowledge the computing time made available to them on the high-performance computer at the NHR Center of TU Dresden. This center is jointly supported by the Federal Ministry of Research, Technology and Space of Germany and the state governments participating in the NHR (www.nhr-verein.de/unsere-partner). Data collection at KCL was part of the SUBER study funded by the Epilepsy Foundation of America.

## Ethical Publication Statement

We confirm that we have read the Journal’s position on issues involved in ethical publication and affirm that this report is consistent with those guidelines.

Both studies were conducted in accordance with the Declaration of Helsinki and were approved by the respective local ethics committees (20-1175; 19/LO/0354). Informed consent was obtained from all participants.

## Author Contributions

H.Y. and S.K.: conceptualization; data analysis; visualization; writing-original manuscript. D.B.: conceptualization; data analysis; visualization; writing-review and editing. J.M. and N.Z.: writing-review and editing. M.D., M.P.R. and P.F.V.: data curation, writing-review and editing. A.S.B., and R.T.: funding acquisition; supervision; project administration; writing-review and editing.

