## Supplementary Information for "Phase coherence of multidien epilepsy cycles in longitudinal EEG and heart rate recordings"

[6]Equal contribution

**Table S1:** Label definitions and statistics of adherence rates and recording gaps for canine recordings considered in the study.

| | | | | Gap statistics | | | | | |
|---|---|---|---|---|---|---|---|---|---|
| | | Adherence rate | | $1h \leq w < 1d$ | | $1d \leq w < 9d$ | | $9d \leq w$ | |
| Labels | Portal identifiers | raw | net | # | T | # | T | # | T |
| **included recordings** | | | | | | | | | |
| dog2 | I004_A0003_D001 | 0.74 | 0.91 | 73 | 12.4 | 8 | 32.5 | 2 | 88.3 |
| dog3 | I004_A0002_D001 | 0.47 | 0.96 | 12 | 2.7 | 3 | 3.5 | 4 | 230.0 |
| dog6 | I004_A0001_D001 | 0.91 | 0.91 | 14 | 3.8 | 0 | - | 0 | - |
| dog7 | I004_A0002_D002 | 0.98 | 0.98 | 1 | 0.9 | 0 | - | 0 | - |
| dog8 | I004_A0004_D001 | 0.71 | 0.97 | 26 | 5.1 | 1 | 1.1 | 2 | 88.1 |
| **excluded recordings** | | | | | | | | | |
| - | I004_A0006_D001 | 0.01 | 0.03 | - | | | | | |
| - | I004_A0007_D002 | 0.22 | 0.33 | - | | | | | |
| - | I004_A0008_D002 | 0.08 | 0.19 | - | | | | | |
| - | I004_A0009_D002 | 0.55 | 0.60 | - | | | | | |

#,T: the number of gaps and their cumulative duration in days; $w$: gap width. Raw adherence is calculated over the complete recording period, whereas net adherence excludes gaps of ($\geq 9$) days. Recordings with net adherence <0.70 were excluded from the analysis.

**Table S2:** Demographic and clinical characteristics of the sqEEG cohort.

| | Demographics | | Implant | | Wearable | |
|---|---|---|---|---|---|---|
| Subject | Sex | Age range (y) | Hemisphere | Location (based on the 10-20 system) | Recorded | Analyzed |
| UKFR-01 | M | 41 – 45 | R | temporal (F8-T6) | No | |
| UKFR-03 | F | 31 – 35 | R | temporal (F8-T6) | No | |
| UKFR-04 | F | 46 – 50 | R | temporal (F8-T6) | No | |
| UKFR-05 | F | 56 – 60 | R | temporal (F8-T6) | No | |
| UKFR-07 | M | 46 – 50 | R | temporal (F8-T6) | No | |
| UKFR-09 | F | 26 – 30 | L | temporal (F7-T5) | No | |
| UKFR-10 | M | 51 – 55 | L | temporal (F7-T5) | No | |
| UKFR-11 | M | 56 – 60 | R | temporal (F8-T6) | No | |
| UKFR-12 | M | 56 – 60 | R | temporal (F8-T6) | No | |
| UKFR-14 | F | 51 – 55 | R | temporal (F8-T6) | No | |
| UKFR-15 | M | 51 – 55 | R | temporal (F8-T6) | No | |
| UKFR-16 | M | 36 – 40 | L | temporal (F7-T5) | No | |
| UKFR-17 | F | 56 – 60 | L | temporal (F7-T5) | No | |
| UKFR-18 | M | 26 – 30 | L | temporal (F7-T5) | No | |
| 1JSZ6 | | | R | frontotemporal (F4-T4) | Yes | Yes |
| 3ZL8B | | | L | frontotemporal (F3-T3) | Yes | Yes |
| F88R2[1] | Not available[2] | | L | temporal (F7-T3) / frontotemporal (F3-T3) | Yes | Yes |
| ZBJBD | | | R | frontotemporal (F4-T4) | Yes | Yes |
| PN12G | | | L | frontotemporal (F3-T3) | Yes | No[3] |

M: male, F: female, L: left, R: right

[1]Patient implanted twice. [2]Age range of the original KCL cohort ($n = 10$): 29 – 64; Sex: 1:1 [3]No valid interval.

### S-I. sqEEG artifact rejection

We first defined our main feature extraction units as 15-second non-overlapping segments and then applied a two-pass artifact rejection strategy. The first pass eliminated gross amplitude artifacts exceeding the device's dynamic range of $\pm 350.26\ \mu$V, as well as flatlines lasting longer than 100 ms. In the second pass, to identify more complex morphologies of non-physiological artifacts, we computed the variance of all remaining segments and selected the top 2% for further analysis, thereby reducing the computational load of the subsequent step. In these suspect segments, we computed a local smoothness ratio (SR) on 1-second sliding sub-segments with 75% overlap, defined as the local variance divided by the mean absolute first difference of the signal:

$$\text{SR} = \frac{\text{Var}(x)}{\text{mean}(|\Delta x|)}$$

The SR threshold for artifact rejection was empirically set to 2500. If an artifact occurred within 1 second of the original segment boundary, the neighboring 15-second segment was conservatively rejected as well.

### S-II. Features

We consider both univariate and bivariate features. The complete list is provided in Table S3, and their definitions are detailed below.

**Table S3:** List of univariate and bivariate features considered.

| Feature | Label |
| --- | --- |
| ***Univariate features*** | |
| Coefficients of AR model | c |
| Mean prediction error of AR model | e |
| Autocorrelation time | $\tau_{acf}$ |
| Band power spectrum | p |
| Statistic moments | y |
| ***Bivariate features*** | |
| Mean phase coherence H | $\pi_H$ |
| Mean phase coherence R | $\pi_R$ |
| Pearson correlation coefficient in time domain | $C_t$ |
| Linear coherence | $\Gamma$ |
| Pearson correlation coefficient of signal amplitude | $C_r$ |
| Pearson correlation coefficient of signal phase | $C_\theta$ |

Denote a segment of EEG signal of the i-th channel of a subject as $X^{(i)}(t) = \{x_j\}$ with $j = 1, \cdots, N$, where $x_j \equiv x(t_j) = x(t_0 + j * \delta t)$ with the sampling time step $\delta t$, and $N$ is the length of the segment. The Fourier transform of $X(t)$ is denoted as $\tilde{X}(f) = \{\tilde{x}_k\}$ with $k = -N/2, \cdots, N/2 - 1$ for frequency $f = k/N \cdot f_s$, where $f_s = 1/\delta t$.

All features, with the exception of the mean and standard deviation, were computed from individually z-scored segments to reduce correlation with underlying baseline drifts.

### *S-II.1. Univariate features*

#### *Coefficients and error of AR model (c, e)*

A $p$-th order autoregressive (AR) model uses the state variables of the previous $p$ steps to predict the current one. It is defined as

$$x_t = c_0 + \sum_{j=1}^{p} c_j x_{t-j} + \epsilon_t \tag{6}$$

where the coefficient $c_0 = 0$ since the signal was subjected to a mean-shifted transform as part of the data preprocessing, and $\epsilon_t$ is the prediction error of the current time step. In this study we assume $p = 3$ and the coefficients $c_j$ with $j = 1$ to 3 and the mean

$$\overline{\epsilon^2} = \frac{1}{N-p} \sum_{t=p+1}^{N} \epsilon_t^2 \tag{7}$$

are used in our univariate feature sets.

#### *Autocorrelation time ($\tau_{acf}$)*

For each channel, we computed the lag $\tau$ at half-maximum of the autocorrelation function as a measure of critical slowing[20] defined as:

$$\tau = \min\{\lambda \in \{1, \ldots, N-1\} \mid \rho(\lambda) < 0.5\} \tag{8}$$

where $\rho(\lambda)$ is the normalized autocorrelation at lag $\lambda$:

$$\rho(\lambda) = \frac{R(\lambda)}{R(0)} = \frac{\sum\limits_{j=1}^{N-\lambda} (x_j - \bar{x})(x_{j+\lambda} - \bar{x})}{\sum\limits_{j=1}^{N} (x_j - \bar{x})^2}. \tag{9}$$

Here, $R(\lambda)$ represents the autocorrelation at lag $\lambda$, and $R(0)$ is the autocorrelation at zero lag.

#### *Band power spectra (p)*

Denoting $\{p(f)\} = \{| \tilde{x}_k |^2\}$ the band power spectra can be defined as

$$p_m = \frac{1}{P} \sum_{f=f_l^{(m)}}^{f=f_h^{(m)}} p(f) \tag{10}$$

where

$$P = \sum_{f=f_s/N}^{f_s/2} p(f) \tag{11}$$

is the total power and $f_l^{(m)}$ and $f_h^{(m)}$ are the edge frequencies of the $m-$th band.

We use here the power bands $(\delta, \theta, \alpha, \beta, \gamma)$ with the division frequencies of 4 Hz, 8 Hz, 13 Hz, and 30 Hz, respectively.

#### *Statistical moments (y)*

To characterize the fluctuations of EEG signal in time domain, we use the mean

$$\bar{x} = \frac{1}{N} \sum_{j=1}^{N} x_j \tag{12}$$

the skewness

$$\chi = \frac{1}{N} \sum_{j=1}^{N} (x_j/\sigma)^3 \tag{13}$$

and the kurtosis

$$\kappa = [\frac{1}{N}\sum_{j=1}^{N}(x_j/\sigma)^4] - 3 \tag{14}$$

where the standard deviation

$$\sigma = \sqrt{\frac{1}{N}\sum_{j=1}^{N} x_j^2}. \tag{15}$$

### *S-II.2. Bivariate features*

#### *Cross-channel Pearson correlation coefficient in time domain ($C_t$)*

For two channels $m$ and $n$ the cross channel correlation in time domain is defined as

$$C_t^{mn} = \frac{\sum_{t=1}^{N} x_t^{(m)} x_t^{(n)}}{\sqrt{\sum_{t=1}^{N}(x_t^{(m)})^2 \sum_{t=1}^{N}(x_t^{(n)})^2}}. \tag{16}$$

#### *Linear coherence ($\Gamma$)*

The linear coherence of two channels is normally calculated as

$$\Gamma^{mn} = \frac{\mid \sum_f \tilde{x}_f^{(m)} \cdot \tilde{x}_f^{*(n)} \mid}{\sqrt{\sum_f \mid \tilde{x}_f^{(m)} \mid^2 \sum_f \mid \tilde{x}_f^{(n)} \mid^2}}. \tag{17}$$

where the superscript $*$ denotes the complex conjugate.

#### *Cross-channel correlation in frequency domain ($C_r$, $C_\theta$)*

Fourier transform $\tilde{X}(f)$ of $X(t)$ can be rewritten as $\tilde{X}(f) = \{\tilde{x}_k\} = \{r_k e^{i\theta_k}\}$, where $r_k$ and $\theta_k$ are the amplitude and phase at the frequency $f = \frac{k}{N} f_s$.

The cross-channel correlations in frequency domain are defined as

$$C_r^{mn} = \frac{\sum_f r^{(m)} r^{(n)}}{\sqrt{\sum_f (r^{(m)})^2 \sum_f (r^{(n)})^2}} \tag{18}$$

and

$$C_\theta^{mn} = \frac{\sum_f \theta^{(m)} \theta^{(n)}}{\sqrt{\sum_f (\theta^{(m)})^2 \sum_f (\theta^{(n)})^2}} \tag{19}$$

respectively.

#### *Mean phase coherence ($\pi_R$, $\pi_H$)*

Hilbert transform (HT) of a signal $x(t)$ is defined as

$$x_H(t) = \frac{1}{\pi} P.V. \int_{-\infty}^{+\infty} \frac{x(t')}{t - t'} dt' \tag{20}$$

where P.V. denotes the Cauchy principal value. By using $x_H(t)$ an analytic signal $\xi(t)$ can be constructed for $x(t)$

$$\xi(t) = x(t) + i x_H(t) = A(t) e^{i\phi(t)} \tag{21}$$

where $A(t)$ and $\phi(t)$ are the instantaneous amplitude and phase of the signal $x(t)$.

Phase synchronization between signals of two channels $i$ and $j$ can be characterized by a mean phase coherence measure, which is defined as

$$\pi_R^{mn} = | \frac{1}{N} \sum_{l=1}^{N} e^{i[\phi^{(m)}(t_l) - \phi^{(n)}(t_l)]} | . \tag{22}$$

Alternatively, the phase difference $\phi^{(m)}(t) - \phi^{(n)}(t)$ is used to construct a distribution on the interval $[0, 2\pi]$ with $L$ bins. The Shannon entropy of the distribution is calculated as

$$I_\phi = - \sum_{i=1}^{L} p_i \ln p_i \tag{23}$$

where $p_i$ is the probability on the $i$-th bin. A second mean phase coherence measure is defined as

$$\pi_H^{mn} = \frac{\ln L}{\ln L - I_\phi}. \tag{24}$$

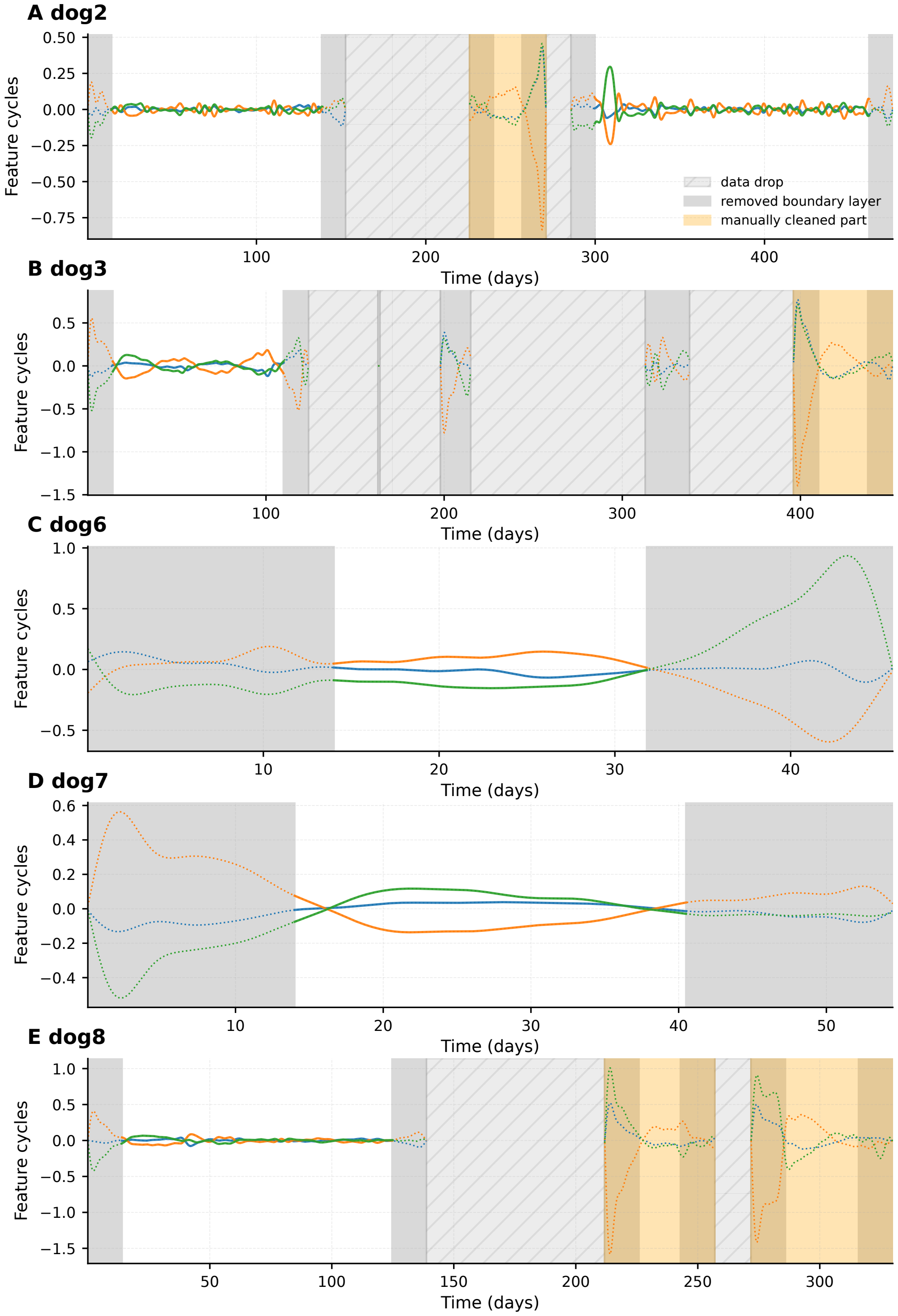



**Figure S1: Elimination of boundary effect of bandpass filtering.** Boundary layers of 2-week width are automatically removed together with the manual remove of segments with visually evident boundary artifacts. Retaining intervals affected by such artifacts could lead to spuriously elevated coherence among cycles.

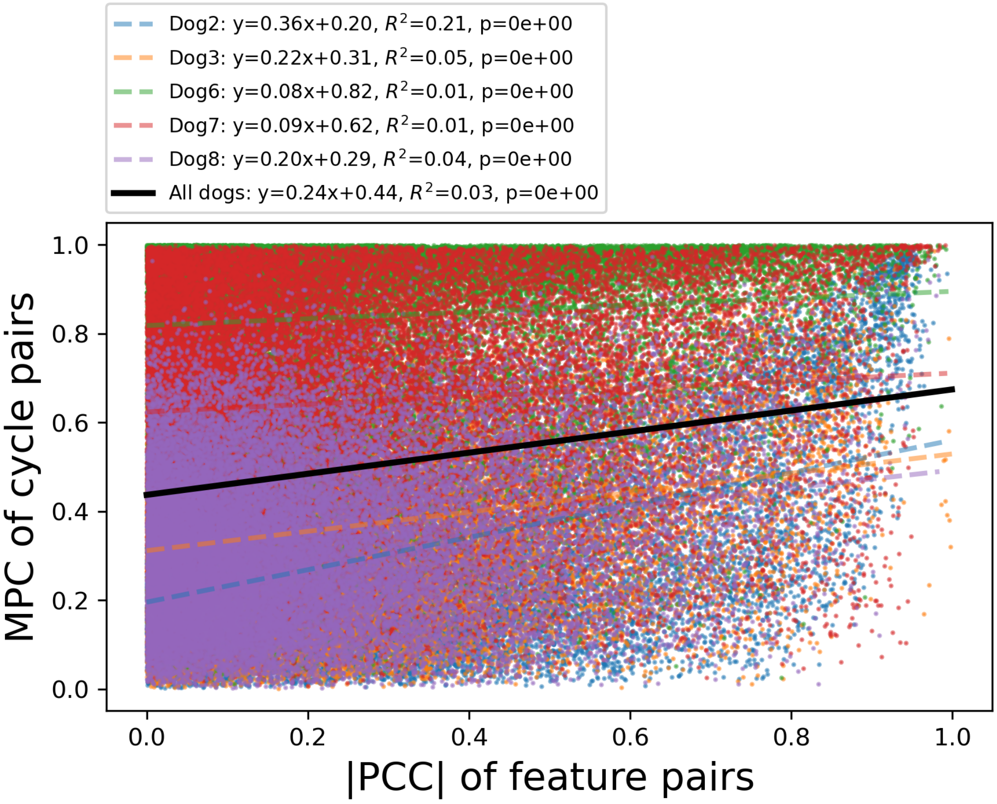


**Figure S2: Mean phase coherence (MPC) of cycle pairs versus absolute Pearson correlation coefficient (PCC) of the corresponding feature pairs.** Linear regression analyses, performed separately for each dog and across all dogs combined, indicate that the observed phase coherence cannot be explained solely by high feature similarity. Data from individual dogs are represented by different colors, with dashed lines indicating dog-specific regression fits and the solid black line indicating the pooled regression across all dogs.

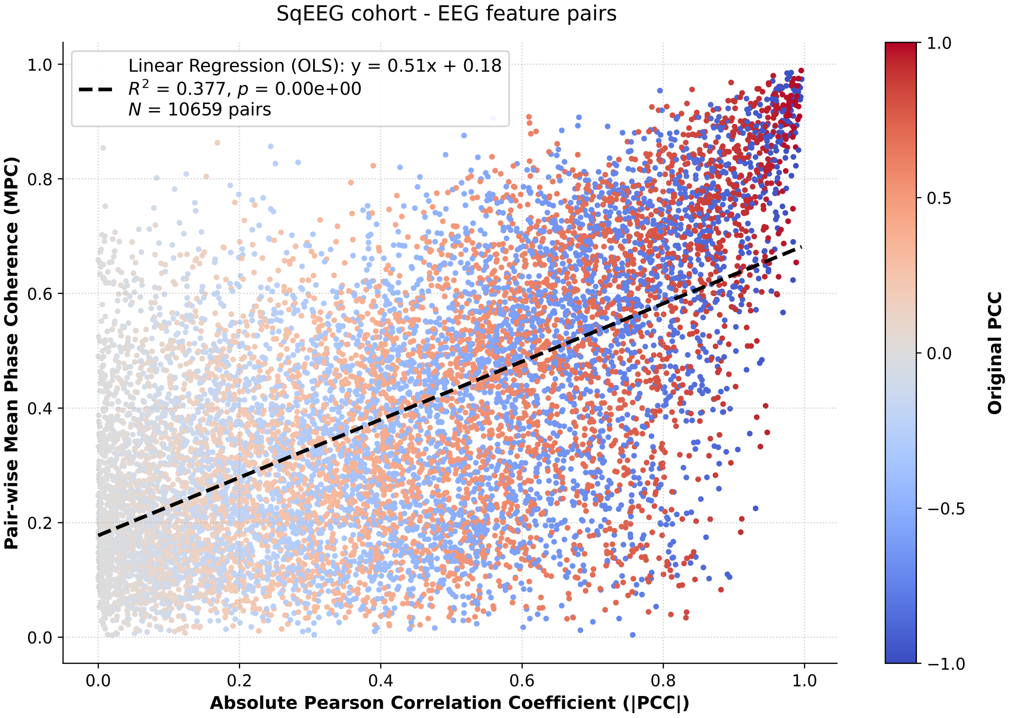


**Figure S3: Mean phase coherence (MPC) of EEG feature cycle pairs versus the absolute Pearson correlation coefficient (|PCC|) across the sqEEG cohort.** The relatively high regression intercept (0.18) and the low level of explained variance ($R^2 = 0.377$) suggest that MPC is not solely driven by PCC.

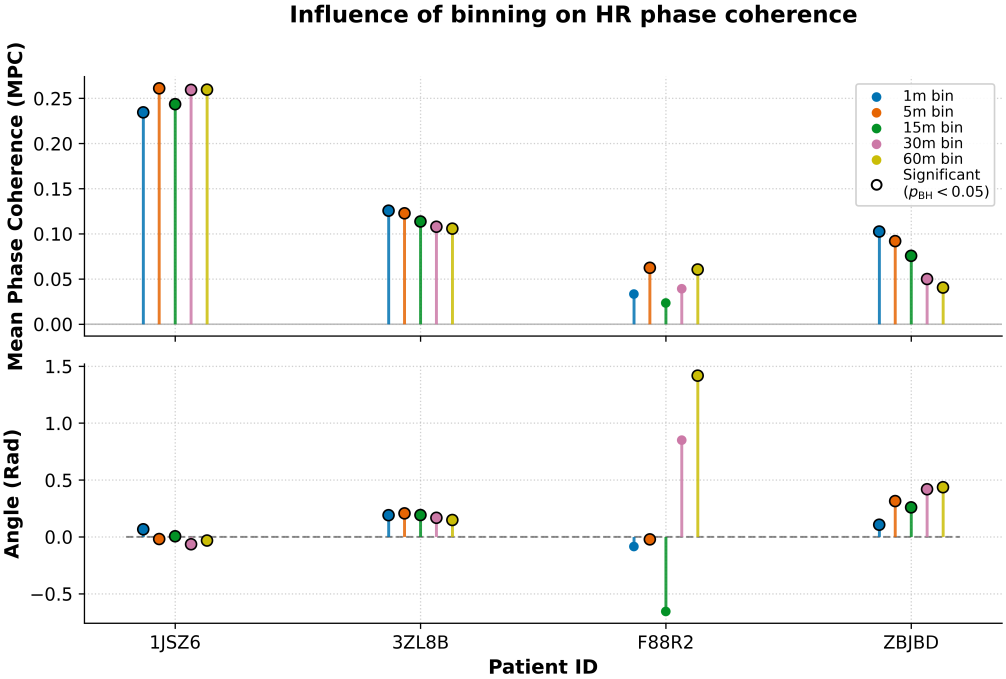


**Figure S4: Influence of the selected bin interval on HR-EEG coherence.** Patients F88R2 and ZBJBD show the highest variability in the pairwise coherence between EEG and HR ($R_{p,HR}$) and angle $\Theta_{\mathrm{HR}}$.

**Table S4:** Summary of patient-wise $R_{p,HR}$ and $\Theta_{\mathrm{HR}}$ metrics across different bin sizes ( 1, 5, 15, 30, and 60 min).

| Patient | mean $R_{p,HR}$ | $\sigma$ $R_{p,HR}$ | CV % ($\frac{\sigma}{\mathrm{mean}}$) | mean $\Theta_{\mathrm{HR}}$ (rad) | $\sigma$ $\Theta_{\mathrm{HR}}$ |
| --- | --- | --- | --- | --- | --- |
| 1JSZ6 | 0.25 | ±0.012 | 4.75 | -0.01 | ±0.04 |
| 3ZL8B | 0.12 | ±0.009 | 7.66 | 0.18 | ±0.02 |
| F88R2 | 0.04 | ±0.017 | 39.09 | 0.28 | ±0.76 |
| ZBJBD | 0.07 | ±0.027 | 36.81 | 0.31 | ±0.12 |

**Table S5:** Comparison of global pairwise and group-level phase coherence for sqEEG recordings across different patient stratifications. Values are reported as median [Q1, Q3].

| | | $R_p$ (pairwise coherence) | | | $R_g$ (group-level coherence) | | |
| --- | --- | --- | --- | --- | --- | --- | --- |
| Stratification | Groups ($n_1$ vs $n_2$) | Group 1 | Group 2 | $p$ | Group 1 | Group 2 | $p$ |
| Recording center | UKFR (14) vs KCL (5) | 0.28 [0.22, 0.32] | 0.29 [0.26, 0.35] | 0.840 | 0.38 [0.35, 0.42] | 0.38 [0.38, 0.41] | 0.736 |
| Implantation side | Left (8) vs Right (11) | 0.25 [0.21, 0.29] | 0.31 [0.27, 0.35] | 0.146 | 0.39 [0.33, 0.42] | 0.38 [0.36, 0.42] | 0.824 |
| Sex[*] | Female (6) vs Male (8) | 0.22 [0.20, 0.29] | 0.29 [0.27, 0.33] | 0.100 | 0.35 [0.32, 0.38] | 0.41 [0.37, 0.43] | 0.064 |
| Seizures recorded | Yes (16) vs No (3) | 0.28 [0.23, 0.33] | 0.30 [0.25, 0.34] | 0.809 | 0.38 [0.36, 0.41] | 0.43 [0.37, 0.46] | 0.534 |

[*] Sex comparison restricted to the 14 UKFR patients for whom individual sex information was available.
Q1 and Q3 denote the 25th and 75th percentiles, respectively. P-values were obtained using two-sided exact permutation tests based on the Wilcoxon rank-sum (Mann–Whitney U) statistic, with group labels permuted while preserving group sizes.

**Table S6:** Theil–Sen regression results for the relationship between phase coherence metrics and clinical variables.

| Metric | Predictor | $n$ | $\beta$ | Intercept | 95% CI | Kendall $\tau$ | Kendall $p$ |
| --- | --- | --- | --- | --- | --- | --- | --- |
| | Duration | 19 | 0.000 | 0.262 | -0.000 − 0.000 | 0.088 | 0.629 |
| $R_p$ | Adh sqEEG | 19 | -0.339 | 0.596 | -0.808 − 0.431 | -0.174 | 0.308 |
| | Sz | 19 | 0.001 | 0.260 | -0.000 − 0.001 | 0.285 | 0.092 |
| | Age | 14 | 0.001 | 0.227 | -0.003 − 0.004 | 0.134 | 0.509 |
| | Duration | 19 | 0.000 | 0.378 | -0.000 − 0.000 | 0.006 | 1.000 |
| $R_g$ | Adh sqEEG | 19 | 0.419 | 0.776 | -0.783 − 0.306 | -0.234 | 0.170 |
| | Sz | 19 | 0.000 | 0.373 | -0.001 − 0.001 | 0.154 | 0.361 |
| | Age | 14 | 0.000 | 0.358 | -0.003 − 0.003 | 0.022 | 0.912 |

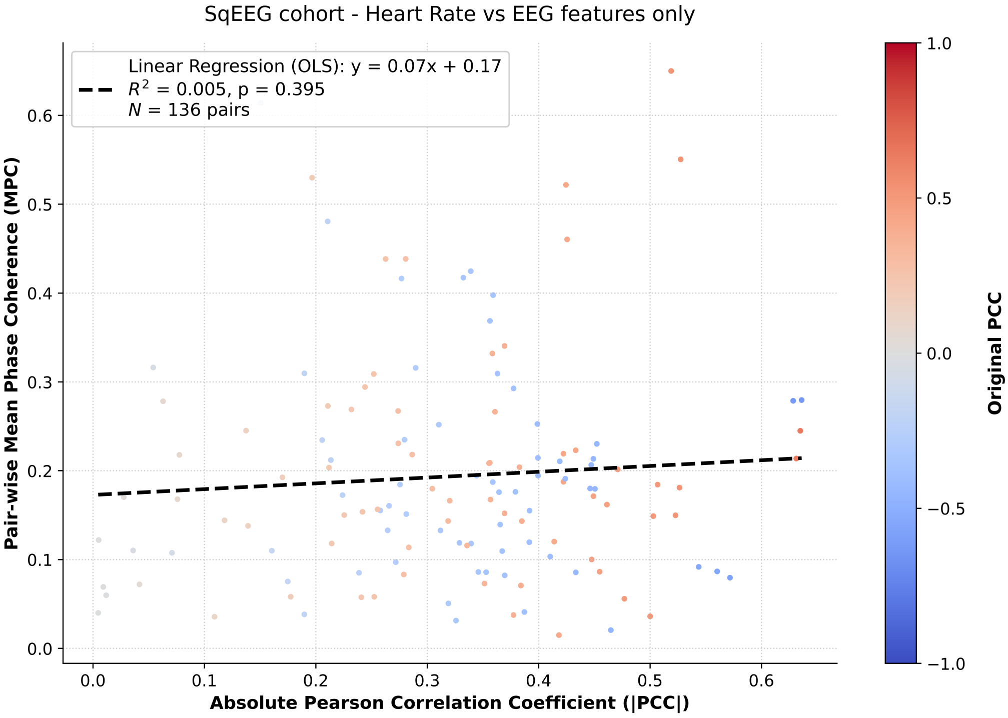


**Figure S5: Mean phase coherence (MPC) versus the absolute Pearson correlation coefficient (|PCC|) of EEG–HR feature pairs across four patients with wearable recordings.** The relatively high regression intercept (0.17) and non-significant slope ($\beta = 0.07$) that EEG–HR coherence is not primarily explained by the magnitude of the linear correlation between the corresponding features.
